# Prognostic Impact of Combined Nutritional Assessment Using the Prognostic Nutritional Index and Geriatric Nutritional Risk Index in Patients Undergoing Transcatheter Aortic Valve Implantation

**DOI:** 10.64898/2026.12.14.26370487

**Authors:** Yoshihito Okumura, Arudo Hiraoka, Yoshitaka Naito, Toshinobu Yoshida, Tomofumi Nakatsukasa, Satoru Kishimoto, Genta Chikazawa

## Abstract

**Background:** Malnutrition predicts adverse outcomes after transcatheter aortic valve implantation (TAVI). The Prognostic Nutritional Index (PNI) and Geriatric Nutritional Risk Index (GNRI) are widely used tools reflecting different aspects of nutritional status. We investigated whether combining assessments improves risk stratification after TAVI.

**Methods:** This retrospective study included 801 patients who underwent TAVI. We determined study-specific PNI and GNRI cutoffs using ROC analysis. Patients were classified into four groups according to combined PNI/GNRI status. The primary endpoint was long-term all-cause mortality.

**Results:** Cutoff values were 42.4 for PNI and 96.7 for GNRI. PNI and GNRI were strongly correlated (Spearman’s ρ = 0.721, *P* < 0.001), but showed moderate categorical agreement (Cohen’s κ = 0.551); 180 patients (22.5%) had discordant classifications. In multivariable Cox analysis, GNRI was independently associated with long-term mortality (adjusted HR 0.97, 95% CI 0.947–0.987, *P* = 0.001), whereas PNI was not (adjusted HR 1.00, 95% CI 0.964–1.034, *P* = 0.925). Compared with patients with High PNI/High GNRI, mortality was higher in those with Low PNI/High GNRI (adjusted HR 1.85, 95% CI 1.077–3.190, *P* = 0.026), High PNI/Low GNRI (adjusted HR 2.30, 95% CI 1.416–3.729, *P* < 0.001), and Low PNI/Low GNRI (adjusted HR 2.48, 95% CI 1.680–3.690, *P* < 0.001).

**Conclusions:** Although GNRI showed stronger independent prognostic value than PNI, their moderate agreement and discordance suggest that they capture different aspects of nutritional status. Combined assessment may provide complementary information for nutritional risk stratification after TAVI.

**What Is New?:**

- Combined assessment using PNI and GNRI identified nutritional risk profiles that were not fully captured by either index alone.

**What Are the Clinical Implications?:**

- Combined assessment using the PNI and GNRI may provide additional information for risk stratification in patients undergoing TAVI.

## Introduction

Transcatheter aortic valve implantation (TAVI) has become an established treatment option for patients with severe aortic stenosis across a wide range of surgical risk.^1–3^ As the indications for TAVI have expanded, accurate identification of patients at increased risk of adverse long-term outcomes has become increasingly important. Among various prognostic factors, malnutrition is frequently observed in patients undergoing TAVI and has been consistently associated with higher mortality and adverse clinical outcomes.^4–6^

Several nutritional assessment tools have been used for risk stratification after TAVI. The Prognostic Nutritional Index (PNI), calculated using serum albumin concentration and peripheral lymphocyte count, has been widely used as a nutritional and prognostic marker.^7,8^ In contrast, the Geriatric Nutritional Risk Index (GNRI), calculated using serum albumin concentration and the ratio of actual to ideal body weight, mainly reflects protein-energy nutritional status and weight-related nutritional risk.^9–11^ Although both indices include serum albumin concentration, they may capture different aspects of nutritional status and may therefore provide complementary information.^7–11^

Previous studies have reported the prognostic value of PNI or GNRI in patients undergoing TAVI.^5,6,10,11^ However, most studies have evaluated these indices separately, and the clinical significance of discrepancies between PNI- and GNRI-based nutritional classifications has not been fully investigated. Because PNI and GNRI incorporate different nutritional components, patients with discordant classifications may have distinct nutritional characteristics and different prognostic implications. Therefore, this study investigated the prognostic significance of combining PNI and GNRI in patients undergoing TAVI. We further evaluated whether combining these two indices could identify clinically meaningful nutritional profiles, including those of patients with discordant classifications, and provide additional prognostic information for long-term risk stratification beyond that provided by conventional clinical risk factors.

## Methods

### Study Design and Study Population

This retrospective observational study included consecutive patients who underwent TAVI at The Sakakibara Heart Institute of Okayama between 2014 and 2024. Patients receiving chronic dialysis, those with an aborted TAVI procedure or conversion to surgical aortic valve replacement (SAVR), those undergoing balloon aortic valvuloplasty alone, and those with missing data required for nutritional assessment or clinical analyses were excluded. A total of 801 patients were included in the final analysis (Figure 1).

**Figure 1.**
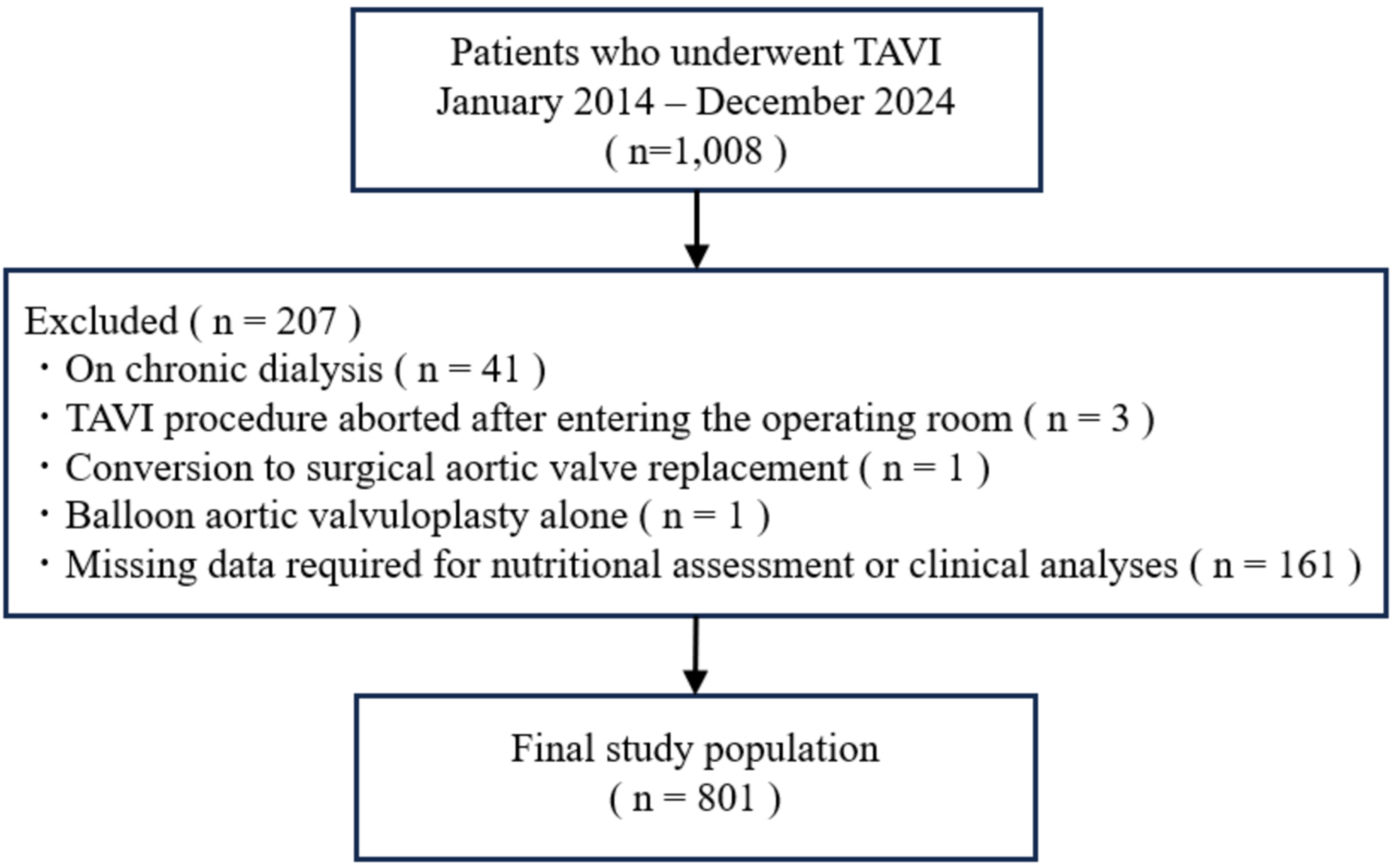
Flow Diagram of Patient Selection. Patients receiving chronic dialysis, those with an aborted TAVI procedure or conversion to surgical aortic valve replacement, those undergoing balloon aortic valvuloplasty alone, and those with missing data required for nutritional assessment or clinical analyses were excluded. Abbreviations: TAVI, transcatheter aortic valve implantation.

### Ethical Considerations

This study was conducted in accordance with the Declaration of Helsinki and approved by the Ethics Committee of The Sakakibara Heart Institute of Okayama (R2026-06-03). The requirement for informed consent was waived because of the retrospective design, and an opt-out option was provided via the institutional website.

### Data Collection

Baseline characteristics, laboratory findings, echocardiographic parameters, procedural characteristics, and clinical outcomes were collected from electronic medical records. Laboratory measurements for nutritional assessment were obtained before TAVI.

### Nutritional Assessment

The PNI was calculated as:

PNI = 10 × serum albumin (g/dL) + 0.005 × total lymphocyte count (/mm³).^7^

The GNRI was calculated as:

GNRI = (14.89 × serum albumin [g/dL]) + (41.7 × body weight / ideal body weight).^9^

The body weight/ideal body weight ratio was set to 1 when the actual body weight exceeded the ideal body weight. Because established cutoff values for PNI and GNRI in patients undergoing TAVI are lacking, study-specific cutoff values were determined using receiver operating characteristic (ROC) curve analysis with the Youden index, based on long-term all-cause mortality. Using these cutoff values, patients were classified into four nutritional profiles: High PNI/High GNRI, Low PNI/High GNRI, High PNI/Low GNRI, and Low PNI/Low GNRI.

### Clinical Outcomes

The primary endpoint was long-term all-cause mortality after TAVI. Follow-up information was obtained from outpatient visits or hospital records. Survival time was calculated from the date of TAVI to death or the last clinical follow-up.

### Statistical Analysis

Continuous variables are presented as median (interquartile range), and categorical variables as number (percentage). Comparisons among the four nutritional groups were performed using the Kruskal–Wallis test for continuous variables and the chi-square test for categorical variables, as appropriate. ROC curve analysis was used to determine the optimal cutoff values for PNI and GNRI in predicting long-term all-cause mortality using the Youden index. The correlation between continuous PNI and GNRI values was evaluated using Spearman’s rank correlation coefficient, whereas agreement between the categorical classifications was assessed using Cohen’s kappa coefficient. Survival curves were estimated using the Kaplan–Meier method and compared using the log-rank test. Multivariable Cox proportional hazards regression analyses were performed to identify independent predictors of long-term all-cause mortality. Two models were constructed. In the first model, continuous PNI and GNRI values were simultaneously included to evaluate their independent prognostic significance. In the second model, the combined nutritional profiles were analyzed using the High PNI/High GNRI group as the reference category. Both models were adjusted for age, sex, estimated glomerular filtration rate, hemoglobin, New York Heart Association functional class III– IV, Clinical Frailty Scale score ≥4, Society of Thoracic Surgeons score, and non-transfemoral access. Hazard ratios (HR) are presented with 95% confidence intervals (CI). A two-sided *P* value <0.05 was considered statistically significant. All statistical analyses were performed using EZR (version 1.70; Saitama Medical Center, Jichi Medical University, Saitama, Japan), a graphical user interface for R (The R Foundation for Statistical Computing, Vienna, Austria).

## Results

### Patient Characteristics

A total of 801 patients who underwent TAVI were included in the final analysis (Figure 1). During a median follow-up of 772 days [373–1,434 days], 209 patients (26.1%) died from any cause. The median age was 86 [82–89] years, and 244 patients (30.5%) were men. The median body mass index was 22.2 [20.0–24.7] kg/m², and the median estimated glomerular filtration rate was 45.5 [34.6–57.6] mL/min/1.73 m². Hypertension was present in 654 patients (81.6%), and the median left ventricular ejection fraction was 64 [55–69] %. NYHA functional class III–IV was observed in 232 patients (29.0%), and 661 patients (82.5%) had a Clinical Frailty Scale score ≥4. The median STS score was 9.4 [6.4–14.2] %, and a non-transfemoral approach was used in 96 patients (12.0%). The median PNI and GNRI were 42.8 [38.4–46.4] and 96.2 [89.1–103.4], respectively. The baseline characteristics of the study population are summarized in Table 1.

**Table 1.** Baseline Characteristics of the Study Population. Continuous variables are presented as median [IQR], and categorical variables as number (%). Abbreviations: BNP, B-type natriuretic peptide; CFS, Clinical Frailty Scale; CRP, C-reactive protein; eGFR, estimated glomerular filtration rate; GNRI, Geriatric Nutritional Risk Index; LVEF, left ventricular ejection fraction; NYHA, New York Heart Association; PNI, Prognostic Nutritional Index; SVI, stroke volume index; STS, Society of Thoracic Surgeons; TAVI, transcatheter aortic valve implantation; TF, transfemoral.

| Variables | Total<br>(n = 801) |  |
|---|---|---|
| Follow-up, days | 772 | [373 – 1,434] |
| Age, years | 86 | [82 – 89] |
| Male sex, n | 244 | (30.5) |
| Body mass index, kg/m<sup>2</sup> | 22.2 | [20.0 – 24.7] |
| Hypertension, n | 654 | (81.6) |
| Hyperlipidemia, n | 392 | (48.9) |
| Diabetes mellitus, n | 276 | (34.5) |
| Atrial fibrillation, n | 168 | (21.0) |
| eGFR, mL/min/1.73 m<sup>2</sup> | 45.5 | [34.6 – 57.6] |
| Hemoglobin, g/dL | 11.3 | [10.3 – 12.4] |
| Albumin, g/dL | 3.6 | [3.3 – 3.9] |
| CRP, mg/dL | 0.112 | [0.046 – 0.403] |
| BNP, pg/mL | 179.2 | [81.8 – 441.9] |
| LVEF, % | 64 | [55 – 69] |
| LVEF < 40%, n | 86 | (10.7) |
| NYHA III–IV, n | 232 | (29.0) |
| SVI, mL/m<sup>2</sup> | 46.2 | [38.7 - 54.3] |
| Mean PG, mmHg | 46 | [38 – 58] |
| CFS ≥ 4, n | 661 | (82.5) |
| STS score, % | 9.4 | [6.4 - 14.2] |
| non-TF approach, n | 96 | (12.0) |
| PNI | 42.8 | [38.4 – 46.4] |
| GNRI | 96.2 | [89.1 - 103.4] |
| Post-TAVI stay, days | 9 | [7 – 15] |

### Association Between Nutritional Indices and Long-Term Mortality

In univariable Cox regression analysis, both lower PNI and GNRI were significantly associated with higher long-term all-cause mortality (HR per unit increase 0.94, 95% CI 0.916–0.955, *P* < 0.001 and HR per unit increase 0.95, 95% CI 0.943–0.967, *P* < 0.001, respectively). In multivariable Cox regression analysis including both indices as continuous PNI and GNRI values, GNRI remained independently associated with long-term all-cause mortality (adjusted HR 0.97, 95% CI 0.947– 0.987, *P* = 0.001), whereas PNI was not (adjusted HR 1.00, 95% CI 0.964–1.034, *P* = 0.925) (Table 2).

**Table 2.** Univariable and Multivariable Cox Regression Analysis of Continuous PNI and GNRI. All variables listed in the table were included in the multivariable model.

| Variable | Univariable HR | 95% CI | *P* | Multivariable HR | 95% CI | *P* |
|---|---|---|---|---|---|---|
| Age (per 1 year) | 1.05 | 1.014 - 1.078 | 0.005 | 1.03 | 0.998 – 1.061 | 0.069 |
| Sex (male) | 1.63 | 1.230 – 2.147 | <0.001 | 1.82 | 1.358 – 2.436 | <0.001 |
| eGFR<br>(per 1 mL/min/1.73 m<sup>2</sup>) | 0.98 | 0.974 – 0.991 | <0.001 | 0.99 | 0.979 – 0.997 | 0.008 |
| Hemoglobin<br>(per 1 g/dL) | 0.82 | 0.751 – 0.905 | <0.001 | 0.95 | 0.861 – 1.053 | 0.343 |
| NYHA III-IV | 2.09 | 1.592 – 2.754 | <0.001 | 1.44 | 1.063 – 1.946 | 0.019 |
| CFS≥4 | 2.20 | 1.414 – 3.408 | <0.001 | 1.88 | 1.188 – 2.975 | 0.007 |
| STS score (per 1%) | 1.04 | 1.023 – 1.047 | <0.001 | 1.01 | 0.996 – 1.024 | 0.165 |
| non-TF approach | 1.68 | 1.169 – 2.402 | 0.005 | 1.55 | 1.060 – 2.277 | 0.024 |
| PNI | 0.94 | 0.916 – 0.955 | <0.001 | 1.00 | 0.964 – 1.034 | 0.925 |
| GNRI | 0.95 | 0.943 – 0.967 | <0.001 | 0.97 | 0.947 – 0.987 | 0.001 |

Abbreviations: HR, hazard ratio; CI, confidence interval. Other abbreviations are defined in Table 1.

### Correlation and Agreement Between PNI and GNRI

Receiver operating characteristic curve analysis identified study-specific cutoff values of 42.4 for PNI and 96.7 for GNRI based on long-term all-cause mortality (Figure 2). PNI and GNRI demonstrated a strong positive correlation as continuous variables (Spearman’s ρ = 0.721, *P* < 0.001). However, agreement between categorical classifications based on these cutoff values was only moderate (Cohen’s κ = 0.551). Among the 801 patients, 180 (22.5%) showed discordant nutritional classifications, including 74 patients with Low PNI/High GNRI and 106 with High PNI/Low GNRI (Table 3).

**Figure 2.**
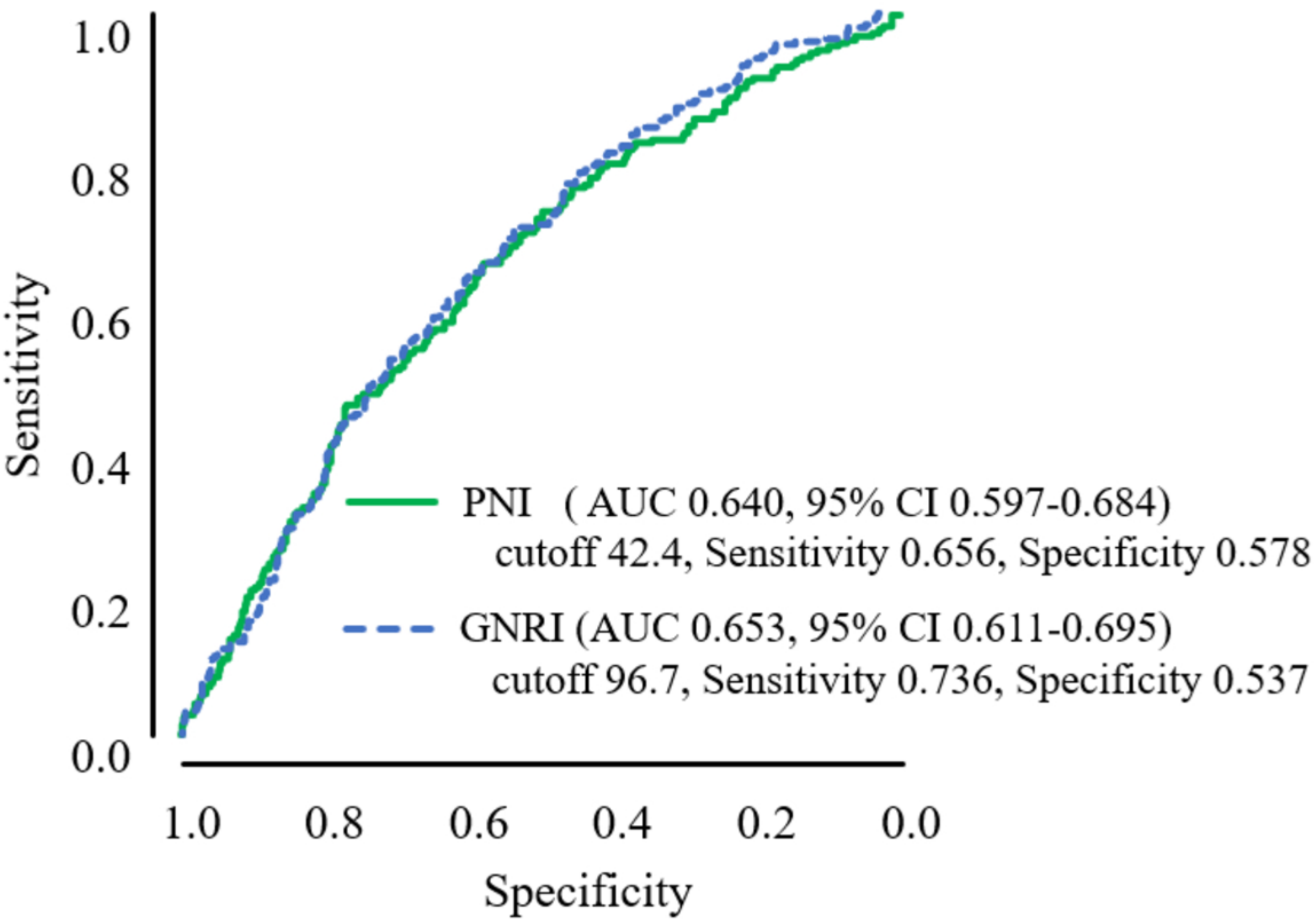
Receiver operating characteristic curves for PNI and GNRI. Receiver operating characteristic curves of PNI and GNRI based on long-term all-cause mortality after TAVI. Study-specific cutoff values were determined using the Youden index. Abbreviations: PNI, prognostic nutritional index; GNRI, geriatric nutritional risk index; AUC, area under the curve; CI, confidence interval.

**Table 3.** Agreement between PNI and GNRI classifications was assessed using an unweighted Cohen’s kappa coefficient. Agreement between PNI and GNRI classifications was moderate (unweighted Cohen’s κ = 0.551). Abbreviations are defined in Table 1.

|  |  | GNRI, n (%) |  | Total |
|  |  | < 96.7 Low GNRI | ≥ 96.7 High GNRI |  |
|---|---|---|---|---|
| PNI, n (%) | < 42.4 Low PNI | 313 (39.1) | 74 (9.2) | 387 (48.3) |
|  | ≥ 42.4 High PNI | 106 (13.2) | 308 (38.5) | 414 (51.7) |
|  | Total | 419 (52.3) | 382 (47.7) | 801 (100.0) |

Abbreviations are defined in Table 1.

Based on the optimal cutoff values of PNI (42.4) and GNRI (96.7), patients were classified into four nutritional profiles: High PNI/High GNRI (n = 308), Low PNI/High GNRI (n = 74), High PNI/Low GNRI (n = 106), and Low PNI/Low GNRI (n = 313). Baseline clinical characteristics are summarized in Table 4. Compared with the High PNI/High GNRI group, patients in the Low PNI/Low GNRI group were older, had lower body mass index, hemoglobin and serum albumin levels, smaller left ventricular ejection fraction, and higher levels of C-reactive protein and B-type natriuretic peptide. They also had a higher prevalence of atrial fibrillation, advanced heart failure symptoms, frailty, and higher Society of Thoracic Surgeons scores.

**Table 4.** Baseline Characteristics According to Combined PNI and GNRI Categories. Continuous variables are presented as median [IQR], and categorical variables as number (%). P values were calculated using the Kruskal–Wallis test for continuous variables and the chi-square test for categorical variables, as appropriate. Nutritional profiles were defined according to cutoff values of 42.4 for PNI and 96.7 for GNRI. Abbreviations are defined in Table 1.

| Variables | High PNI<br>/High GNRI<br>(n = 308) |  | Low PNI<br>/ High GNRI<br>(n = 74) |  | High PNI<br>/ Low GNRI<br>(n = 106) |  | Low PNI<br>/ Low GNRI<br>(n = 313) |  | *P* |
|---|---|---|---|---|---|---|---|---|---|
| Age, years | 84 | [82 – 88] | 86 | [83 – 89] | 86 | [83 – 89] | 86 | [83 – 90] | <0.001 |
| Male sex, n | 102 | (33.1) | 18 | (24.3) | 29 | (27.4) | 95 | (30.4) | 0.419 |
| Body mass index, kg/m<sup>2</sup> | 23.9 | [22.2 - 26.1] | 25.2 | [23.8 - 27.9] | 20.1 | [18.6 - 20.9] | 20.6 | [18.7 - 22.5] | <0.001 |
| Hypertension, n | 268 | (87.0) | 59 | (79.7) | 81 | (76.4) | 246 | (78.6) | 0.019 |
| Hyperlipidemia, n | 171 | (55.5) | 38 | (51.4) | 53 | (50) | 130 | (41.5) | 0.006 |
| Diabetes mellitus, n | 118 | (38.3) | 29 | (39.2) | 30 | (28.3) | 99 | (31.6) | 0.130 |
| Atrial fibrillation, n | 49 | (15.9) | 21 | (28.4) | 15 | (14.2) | 83 | (26.5) | 0.001 |
| eGFR, mL/min/1.73 m<sup>2</sup> | 46.9 | [35.9 - 57.6] | 42.1 | [32.7 - 54.2] | 50.1 | [36.4 - 60.6] | 43.6 | [32.5 - 56.3] | 0.019 |
| Hemoglobin, g/dL | 11.9 | [10.9 - 13.0] | 11.2 | [10.1 - 12.0] | 11.5 | [10.6 - 12.5] | 10.7 | [9.6 - 11.6] | <0.001 |
| Albumin, g/dL | 4.0 | [3.9 - 4.2] | 3.5 | [3.4 - 3.7] | 3.8 | [3.6 - 3.9] | 3.2 | [2.9 - 3.4] | <0.001 |
| CRP, mg/dL | 0.073 | [0.038 - 0.153] | 0.148 | [0.063 - 0.369] | 0.088 | [0.035 - 0.286] | 0.278 | [0.081 -1.042] | <0.001 |
| BNP, pg/mL | 124.5 | [62.6 - 266.6] | 187.0 | [80.4 - 516.6] | 191.5 | [83.0 - 385.6] | 339.0 | [121.4 -675.7] | <0.001 |
| LVEF, % | 65 | [59 – 69] | 62 | [56 – 68] | 65 | [57 – 69] | 61 | [48 – 68] | <0.001 |
| LVEF < 40%, n | 14 | (4.5) | 8 | (10.8) | 11 | (10.4) | 53 | (16.9) | <0.001 |
| NYHA III–IV, n | 55 | (17.9) | 17 | (23.0) | 22 | (20.8) | 138 | (44.1) | <0.001 |
| SVI, mL/m<sup>2</sup> | 47.8 | [40.9 - 53.8] | 45.6 | [38.7 - 55.2] | 46.9 | [40.6 - 57.5] | 43.9 | [36.4 – 54.3] | 0.013 |
| Mean PG, mmHg | 46 | [38 – 56] | 50 | [41 – 59] | 48 | [38 – 59] | 46 | [37 – 59] | 0.267 |
| CFS ≥ 4, n | 228 | (74.0) | 65 | (87.8) | 85 | (80.2) | 283 | (90.4) | <0.001 |
| STS score, % | 8.4 | [6.0 - 11.9] | 8.8 | [6.7 - 14.6] | 10.0 | [6.5 - 14.5] | 10.5 | [7.0 - 17.1] | <0.001 |
| non-TF approach, n | 33 | (10.7) | 9 | (12.2) | 12 | (11.3) | 42 | (13.4) | 0.770 |
| PNI | 46.8 | [45.0 - 49.4] | 40.8 | [39.0 - 41.5] | 45.0 | [43.7 - 47.3] | 37.3 | [34.4 - 39.6] | <0.001 |
| GNRI | 104.6 | [101.2 - 110.0] | 100.5 | [98.4 - 104.8] | 94.2 | [91.6 - 95.4] | 87.5 | [81.4 - 91.4] | <0.001 |
| Post-TAVI stay, days | 8 | [6 – 11] | 9 | [7 – 15] | 9 | [6 – 14] | 11 | [7 - 18] | <0.001 |

### Prognostic Value of Combined Nutritional Profiles

The prognostic significance of the combined nutritional profiles was evaluated using the High PNI/High GNRI group as the reference. After adjustment for clinically relevant covariates, all three groups with impaired nutritional status demonstrated significantly higher risks of long-term mortality. Compared with the reference group, adjusted hazard ratios were 1.85 (95% CI 1.077– 3.190, *P* = 0.026) for the Low PNI/High GNRI group, 2.30 (95% CI 1.416–3.729, *P* < 0.001) for the High PNI/Low GNRI group, and 2.48 (95% CI 1.680–3.690, *P* < 0.001) for the Low PNI/Low GNRI group (Table 5).

**Table 5.** Multivariable Cox Regression Analysis of Combined Nutritional Profiles Defined by PNI and GNRI. Multivariable analysis was adjusted for age, sex, eGFR, hemoglobin, NYHA functional class III–IV, CFS ≥4, STS score, and non-TF approach. The High PNI/High GNRI group was used as the reference category. Abbreviations are defined in Table 1 and 2.

| Nutritional profile | Adjusted HR | 95% CI | *P* |
|---|---|---|---|
| High PNI / High GNRI | Reference |  |  |
| Low PNI / High GNRI | 1.85 | 1.077 – 3.190 | 0.026 |
| High PNI / Low GNRI | 2.30 | 1.416 – 3.729 | <0.001 |
| Low PNI / Low GNRI | 2.48 | 1.680 – 3.690 | <0.001 |

Kaplan–Meier analysis demonstrated significant differences in long-term all-cause mortality among the four nutritional profiles (Figure 3A). The High PNI/High GNRI group showed the most favorable survival, whereas the Low PNI/Low GNRI group had the poorest survival. Furthermore, patients with discordant nutritional profiles had significantly poorer survival than those with high PNI and high GNRI. Survival was significantly worse in the Low PNI/High GNRI group than in the High PNI/High GNRI group (*P* = 0.003; Figure 3B) and in the High PNI/Low GNRI group than in the High PNI/High GNRI group (*P* < 0.001; Figure 3C).

**Figure 3.**
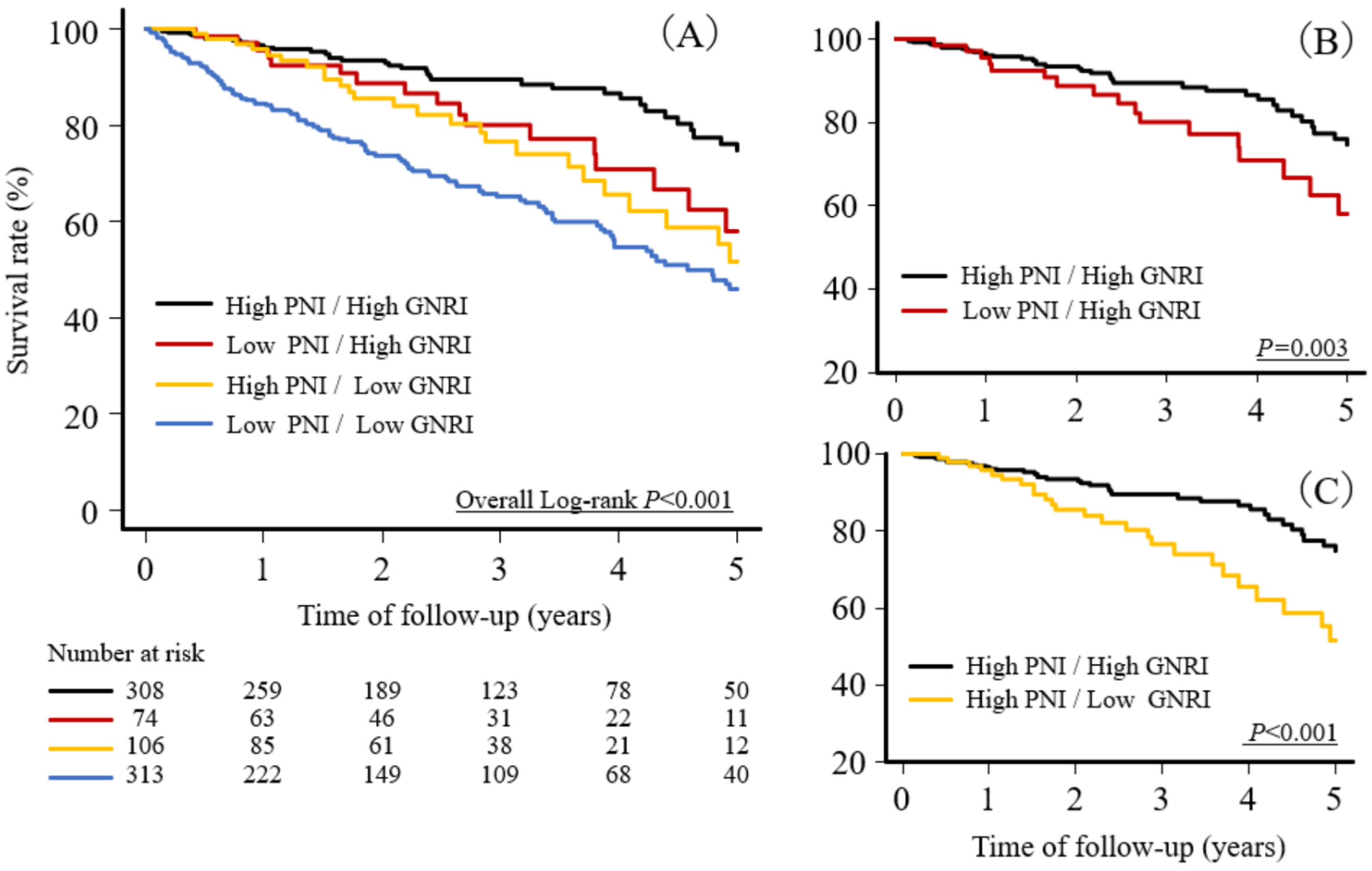
Kaplan–Meier Curves for Long-Term All-Cause Mortality According to Combined PNI/GNRI Nutritional Profiles. Kaplan–Meier curves showing long-term all-cause mortality after TAVI according to combined nutritional profiles. Differences among groups were assessed using the log-rank test. (A) Kaplan–Meier curves according to the four nutritional profiles. (B) Comparison between the High PNI/High GNRI and Low PNI/High GNRI groups. (C) Comparison between the High PNI/High GNRI and High PNI/Low GNRI groups. Abbreviations: PNI, prognostic nutritional index; GNRI, geriatric nutritional risk index.

## Discussion

In this study, we investigated the prognostic significance of combined nutritional assessment using the PNI and GNRI in patients undergoing TAVI. The main findings of the present study are as follows: (1) although PNI and GNRI showed a strong positive correlation, their categorical agreement was only moderate, with discordant classifications observed in 22.5% of patients; (2) when both indices were analyzed simultaneously, GNRI, but not PNI, was independently associated with long-term all-cause mortality; and (3) both discordant groups as well as the Low PNI/Low GNRI group demonstrated significantly higher mortality than the preserved High PNI/High GNRI group. These findings suggest that PNI and GNRI provide overlapping but complementary prognostic information for long-term risk stratification in patients undergoing TAVI.

TAVI has become an established treatment option across a wide range of surgical risk profiles.^1–3^ Among various clinical factors, malnutrition is common in patients undergoing TAVI and has been consistently associated with higher mortality and adverse outcomes.^4–6^ Several nutritional assessment tools have been used in this population to date. PNI, calculated from serum albumin concentration and peripheral lymphocyte count, has been widely used as a nutritional and prognostic marker.^7,8^ In contrast, GNRI, based on serum albumin concentration and the actual-to-ideal body weight ratio, primarily reflects protein-energy nutritional status and weight-related nutritional risk. ^9–11^ Although a previous study suggested that PNI might be superior to GNRI in predicting post-TAVI mortality,^12^ the clinical significance of discrepancies between PNI- and GNRI-based classifications has not been fully investigated.

In elderly and clinically vulnerable populations, malnutrition, frailty, and sarcopenia are important factors associated with adverse clinical outcomes.^4–6,13–15^ Previous studies have reported associations between GNRI and frailty or sarcopenia in older or clinically vulnerable populations.^16–18^ Frailty has also been associated with chronic systemic inflammation.^19^ Indeed, the Clinical Frailty Scale has been validated as an independent predictor of long-term mortality after TAVI,^20^ and the combination of nutritional impairment and elevated inflammatory markers has been associated with increased prognostic risk.^21^ Given that PNI incorporates lymphocyte count, it may capture aspects of immune-inflammatory vulnerability.^8^ However, because we did not systematically measure muscle mass, muscle strength, or inflammatory biomarkers in this study, these biological mechanisms remain speculative and should be considered hypothesis-generating.

When continuous PNI and GNRI values were evaluated simultaneously in the same multivariable model, GNRI remained independently associated with long-term mortality, whereas PNI lost statistical significance. This finding is consistent with previous studies demonstrating the prognostic utility of GNRI in patients undergoing TAVI.^10,11^ Considering the strong correlation between continuous PNI and GNRI, collinearity between the two indices may have attenuated the independent statistical contribution of PNI. Nevertheless, patients in both discordant groups (Low PNI/High GNRI and High PNI/Low GNRI) experienced significantly worse survival than those in the High PNI/High GNRI group. These findings highlight an important clinical insight: assessment using a single nutritional index may fail to identify patients with discordant nutritional profiles who are nevertheless at increased risk of adverse outcomes. In other words, impairment in either the nutritional components reflected by PNI or the body weight-related components reflected by GNRI may carry prognostic significance.

Nutritional status is dynamic, and changes in nutritional risk after TAVI have been associated with long-term mortality and heart failure readmissions.^22^ Serial evaluation before and after TAVI may therefore assist in identifying patients who require dedicated nutritional or functional interventions. Moreover, long-term outcomes after TAVI are influenced by established clinical factors such as baseline renal dysfunction,^23,24^ STS risk score,^25^ advanced age and non-transfemoral access,^26^ unplanned hospital readmissions,^27^ and advanced NYHA functional class.^28^ In very elderly patients undergoing TAVI, frailty and malnutrition have also been identified as important determinants of long-term outcomes.^29^ In conclusion, these findings emphasize the importance of comprehensive nutritional assessment as part of long-term risk evaluation after TAVI. Combined assessment using PNI and GNRI may help identify patients with different patterns of nutritional impairment who could benefit from closer follow-up and targeted nutritional or functional support.

### Study Limitations

This study has several limitations. First, its retrospective single-center design may have introduced selection bias. Second, the ROC-derived cutoff values for PNI and GNRI require external validation. Third, changes in nutritional status during follow-up were not assessed. Fourth, muscle mass, sarcopenia, inflammatory cytokines, and body composition were not evaluated, limiting interpretation of the discordance between PNI and GNRI. Finally, the observational design precludes causal inference.

### Conclusions

Although GNRI showed stronger prognostic value than PNI after TAVI, their moderate agreement and discordance suggest that they reflect different aspects of nutritional status. Combined assessment may improve nutritional risk stratification and identify patients at increased risk of long-term mortality.

## Data Availability

Data will not be shared or will be available upon request.

